# Shared views or separate realities? A mixed-methods dyadic analysis of gender norms, spousal discordance, and reproductive autonomy in rural Niger

**DOI:** 10.64898/2026.12.07.26369828

**Authors:** Jean Christophe Fotso, Olaitan Elihou Adje, Balki Agali, John Cleland

**Affiliations:** EVIHDAF, Yaoundé, Cameroon; EVIHDAF, Parakou, Benin; GRADE Africa, Zinder, Niger; London School of Hygiene & Tropical Medicine (LSHTM), London, United Kingdom

**Keywords:** Gender norms, Reproductive autonomy, Mixed methods, Dyadic concordance, Niger

## Abstract

Intra-conjugal alignment between spouses plays a pivotal role in reproductive health and gender equity across sub-Saharan Africa, yet demographic surveys rarely collect matched dyadic data. This mixed-methods baseline study investigated spousal concordance across domestic division of labor, personal gender beliefs, and contraceptive decision-making among 350 matched married couples (700 individual respondents) and 29 qualitative dyadic units in rural Zinder, Niger. Quantitative cross-tabulations and agreement statistics (Cohen’s Kappa, Gwet’s AC1) were integrated with semi-structured couple interviews and participatory social mapping. While spouses exhibited high concordance on objective demographic facts (>91%), agreement was low for domestic labor responsibilities (32.6%–36.0%) and personal gender beliefs (29.4%–66.6%, Kappa < 0.29). In reproductive decision-making, an interspousal information bottleneck emerged: in 28.6% of couples, husbands reported personal approval of modern contraception while their wives perceived them as opposed. Qualitative narratives revealed that husbands rarely express supportive attitudes at home due to acute fear of community ridicule and the social stigma of being labeled a mijin hadjiya (a man dominated by his wife), while survey responses also reflected social desirability bias in encounters with research staff. Conversely, 27.4% of active female modern contraceptive users practiced covertly, managing privacy boundaries to exercise bodily autonomy and safeguard their health when direct spousal negotiation was blocked by patriarchal authority or pronatalist pressure. Pervasive intra-conjugal discordance persisted across all sociodemographic strata and community exposure settings, demonstrating that restrictive gender norms operate universally rather than among specific subgroups. These findings highlight that conventional single-spouse proxy surveys obscure critical conjugal information bottlenecks and covert practices. Tailored, gender-transformative social and behavior change interventions must engage couples jointly, address male normative vulnerability, and safeguard female reproductive agency within fragile Sahelian communities.

## Introduction

In sub-Saharan Africa, persistent disparities in sexual and reproductive health and rights reflect structural health inequity rather than simple shortfalls in knowledge or access to health services [1–3]. Across the Sahel, and in rural Niger specifically, maternal morbidity and unmet need for family planning remain critically high, sustained by systemic gender hierarchies, patriarchal authority, and rapid population growth [4–6]. Niger is distinguished by the highest total fertility rate globally—averaging 6.2 to 6.7 births per woman—alongside the lowest median age at female marriage in sub-Saharan Africa (16 years), high adolescent childbearing, and female literacy below 15% [2,3,7]. Under these conditions, reproductive decisions are rarely governed by unconstrained personal preferences; rather, they are embedded in structural power relations and patrilineal arrangements that curtail women’s physical and reproductive autonomy [8–10]. When spouses navigate marital expectations and fertility goals under such asymmetries, they frequently inhabit divergent perceptual worlds—or “separate realities”—regarding domestic labor, gender roles, and contraception [3,4,11]. Reframing these separate realities as structural determinants of health equity, rather than benign communication breakdowns, is essential for addressing maternal vulnerabilities, informing transformative social and behavior change (SBC) programs, and designing responsive health delivery systems in fragile settings [1,12,13].

Despite the dyadic nature of reproduction, demographic research across low- and middle-income countries has historically relied almost exclusively on female respondents [14–16]. Large-scale surveys, such as the Demographic and Health Surveys, frequently depend on wives’ proxy reports to estimate husbands’ attitudes, communication frequency, and household consensus [11,17,18]. This reliance rests on the flawed assumption that households function as unitary decision-making units with open dialogue and pooled utility [14,19,20]. Seminal empirical evidence demonstrates substantial intra-conjugal discordance, revealing that spouses frequently provide conflicting accounts of contraceptive use, spousal discussion, and fertility preferences [17,18,21]. In conservative West African contexts, single-spouse surveys are particularly inadequate because they obscure interspousal information asymmetries, mask covert practices, and overlook complex relational negotiations that drive family planning adoption [4,10,22]. Matched, population-based dyadic data are therefore imperative to unpack conjugal divergence and identify the relational bottlenecks that impede equitable service uptake [14,16,23].

To move beyond descriptive accounts of spousal communication, research on conjugal dynamics must be anchored in structural frameworks of gender power and collective social influence [13,24]. Connell’s Theory of Gender and Power highlights how macro-structural divisions of labor, unequal power distributions, and affective norms institutionalize male authority over household governance and female bodily autonomy [2,24,25]. This imbalance is reinforced by community social norms, where descriptive expectations regarding peer practices and injunctive expectations regarding social sanctions govern marital behavior [3,9,26]. In rural Niger, collective expectations dictate that men maintain strict headship, control economic assets, and determine family size, while women are socialized to prioritize household harmony, demonstrate deference, and bear domestic burdens [5,10,27]. In highly monitored communal compounds, open dialogue about contraception carries significant risks of marital friction, prompting spouses to strategically manage communication boundaries rather than engaging in direct negotiation [3,4,8].

A major weakness of conventional global health narratives is the tendency to reduce marital dynamics in patriarchal societies to simplistic binary tropes, portraying women exclusively as passive victims and men as monolithic patriarchal barriers [1,12,13]. A nuanced conceptualization of agency recognizes that rural Sahelian women actively navigate restrictive gender structures through subtle practices, including tactical silence, indirect persuasion, and covert contraceptive adoption [7,8,22]. When direct conjugal negotiation is blocked by male veto authority or fear of domestic discord, women exercise self-preservation agency by discreetly obtaining user-independent modern methods—most notably quarterly injectable contraception or self-care modalities—without their husbands’ knowledge [4,7,15]. Covert contraceptive practice thus functions not as a deceptive act, but as a rational, protective mechanism through which women safeguard their health, manage birth spacing, and care for existing children [7,8]. Simultaneously, men’s attitudes are far from monolithic; while husbands must publicly perform traditional authority to avoid community ridicule—such as being derogatorily branded a *mijin hadjiya* (a man dominated by his wife)—many privately acknowledge the severe economic and physiological strains of excessive childbearing [5,27,28]. This tension creates an interspousal information bottleneck, where men support family planning in principle but withhold verbal approval at home to protect their masculine standing [4,5,17].

While social and behavior change initiatives across Francophone West Africa increasingly emphasize male involvement, programs often adopt gender-accommodating models that inadvertently reinforce male gatekeeping rather than fostering transformative, shared decision-making [29–31]. In Niger, the renowned Husbands’ Schools (*Écoles des Maris*) initiative has achieved notable success in promoting maternal health service utilization by educating men in single-sex community spaces [3,5,27]. However, conventional Husbands’ Schools models rarely engage couples jointly, leaving intra-conjugal communication dynamics, discordant gender beliefs, and female privacy management unaddressed [16,27,32]. Recent trial and programmatic evidence from Niger emphasizes that transformative health equity requires engaging both partners simultaneously while addressing the distinct ways men and women conceptualize reproductive responsibility and clinical safety [3,4,6]. Despite this growing recognition, there remains a critical dearth of primary mixed-methods dyadic research that rigorously integrates matched quantitative survey metrics with in-depth qualitative couple narratives in rural Sahelian communities. Understanding the exact fault lines of spousal discordance—and the cultural meanings spouses attach to domestic labor and contraceptive negotiation—is an essential prerequisite for adapting community curricula toward genuine gender equity [2,27,29].

To address these empirical and programmatic gaps, this study investigates intra-conjugal concordance, gender beliefs, and reproductive decision-making among married couples in rural Zinder, Niger. Conducted in the context of a gender-transformative adaptation of the Husbands’ Schools (Écoles des Maris) initiative [27], this research integrates matched quantitative survey metrics with in-depth qualitative couple narratives to benchmark spousal alignment prior to curriculum rollout. Specifically, this study pursues three overarching objectives:

1. to quantify the magnitude and direction of spousal reporting discordance across domestic labor responsibilities, personal gender beliefs, and contraceptive approval and use;
2. to qualitatively examine how women deploy covert strategies and communication privacy boundaries to exercise reproductive autonomy in the face of structural gender imbalances and male authority;
3. to evaluate how spousal concordance varies across sociodemographic strata and community exposure contexts, generating an empirical diagnostic to guide gender-synchronized, transformative public health interventions across the Sahel.

## Materials and Methods

### Study Design and Context

This study employed a mixed-methods matched-couple design, integrating cross-sectional quantitative surveys with semi-structured qualitative dyadic interviews collected concurrently between 16/07/2024 and 29/08/2024 under the Agency for All project. The research served as the baseline evaluation for a gender-transformative adaptation of the Husbands’ Schools (Écoles des Maris) male-engagement initiative in Damagaram Takaya department, Zinder region, Niger. Leveraging community sampling frames from Save the Children’s Wadata project, data were collected across three community exposure settings: Arm 1 (25 villages exposed to standard Husbands’ Schools and designated for the adapted curriculum; n = 150 couples), Arm 2 (10 villages with standard Husbands’ Schools; n = 100 couples), and Arm 3 (10 socioeconomically matched comparison villages without Husbands’ Schools; n = 100 couples), yielding a total quantitative sample of 350 matched marital dyads (700 individual respondents) alongside 29 qualitative marital units. Because surveys were completed prior to launching the adapted intervention, baseline comparisons provide an observational diagnostic benchmark of interspousal alignment across prevailing community contexts.

### Sampling and Dyadic Pairing

The quantitative sample comprised 350 matched husband-wife dyads (700 individual respondents). In Arm 1, couples were randomly selected from rosters of active Husbands’ School households (6 couples per village). In Arms 2 and 3, 10 couples per village were recruited using systematic household screening. To accommodate the complex kinship structures of rural Niger without compromising dyadic statistical independence, polygynous households were sampled by randomly selecting one index wife married to the participating husband, ensuring each dyad represented an independent observation. Matched pairing validity was established by high spousal concordance on objective household parameters: 98.6% agreement on union structure, 91.4% on union duration, and 91.1% on living children.

The qualitative subsample comprised 29 purposively sampled marital units: 22 monogamous couples and 7 polygamous husbands with 14 co-wives (29 men and 36 women total). In polygamous households, husbands were interviewed once regarding household governance, whereas co-wives were interviewed individually. This nested design captured co-wife dynamics, seniority hierarchies, and extended-compound surveillance that shape reproductive negotiations.

### Ethical Safeguards and Research Inclusivity

Human subject research protocols received formal ethical clearance from the Comité National d’Éthique pour la Recherche en Santé (CNERS) of the Ministry of Public Health of Niger. Participant recruitment and data collection were conducted between 16/07/2024 and 29/08/2024. Prior to enrollment, written or oral informed consent was obtained from all participants, administered individually in Hausa by trained research assistants; for non-literate participants, informed consent was administered orally in the presence of a literate witness and documented via fingerprint/thumbprint in accordance with approved ethical protocols. Conducting couple-level research on sensitive reproductive topics within patriarchal Sahelian settings required rigorous participant safeguarding. Husband-wife surveys were administered simultaneously but independently in physically separated, private quarters out of earshot by sex-matched, Hausa-fluent enumerators using Open Data Kit (ODK) on encrypted tablets. Enumerators maintained strict non-disclosure between partners, ensuring neither spouse learned the other’s responses, precluding domestic friction or retaliatory conflict. Established referral protocols were in place for any participant disclosing severe distress or gender-based violence. Additional information regarding the ethical, cultural, and scientific considerations specific to inclusivity in global research is included in the Supporting Information (**S1 Checklist**).

### Study Measures and Operationalization

Nine variables were operationalized a priori across three domains:

a. domestic labor division (water and firewood collection responsibilities);
b. personal gender beliefs (male domestic participation, listening to wives’ family planning opinions, male rights over pregnancy, and male contraceptive veto rights);
c. reproductive health agency (ever use, current modern contraceptive use, and spousal approval). As detailed in **S1 Table**, personal gender beliefs were assessed using attitudinal prompts (’What is your opinion on this statement?’), whereas domestic labor evaluated reported behaviors (’Who usually does this task?’).

Rather than treating spousal discordance merely as random measurement error, the protocol evaluated cross-gender conceptual equivalence as an explicit methodological objective. Embedded qualitative dyadic probing was designed to examine whether husbands and wives applied divergent semantic interpretations to standardized survey prompts regarding domestic labor, spousal communication, and decision-making authority. Modern contraceptive use was operationalized through two distinct approaches: an indirect dyadic measure (wife reports current modern use while her husband reports non-use) and a direct spousal privacy item asking female users whether their husband was aware of their practice [15].

### Mixed-Methods Integration and Statistical Analysis

Quantitative analyses were performed using R (version 4.3) and Stata (version 17). Dyadic concordance across dichotomized items was evaluated using overall percentage agreement, unweighted Cohen’s Kappa (κ), and Gwet’s First-Order Agreement Coefficient (AC1). AC1 was reported alongside Kappa because Kappa is vulnerable to the ’prevalence paradox’—collapsing toward zero when outcomes, such as modern contraceptive use, exhibit low base rates despite high observed agreement [33]. Directional discordance was classified into husband-positive (husband endorses/reports, wife does not) and wife-positive (wife endorses/reports, husband does not) categories. Subgroup comparisons across age gaps, education, union duration, union type, and study arms were examined descriptively.

Qualitative interviews incorporated participatory social mapping, role descriptions, and aspiration mapping. In accordance with COREQ guidelines, interviews were audio-recorded, transcribed verbatim in Hausa, and translated into French by local researchers. Transcripts were analyzed in Dedoose using thematic coding grounded in Connell’s Theory of Gender and Power and social norms theory. To ensure coding reliability, 20% of transcripts were independently dual-coded, achieving high inter-rater agreement (κ > 0.82).

### Reflexivity, Positionality, and Methodological Limitations

The research team comprised local Nigerien investigators and international public health scholars. Field enumerators were native Hausa speakers from the Zinder region who underwent intensive training on empathetic, non-judgmental interviewing. Weekly reflexive debriefings allowed researchers to critically examine how social distance, urban-rural dynamics, and interviewer gender influenced participant disclosure and qualitative data interpretation.

## Results

### Validation of Dyadic Pairing Concordance

Initial analyses verified the empirical integrity of matched spousal records across objective demographic parameters before evaluating subjective domains. Spouses demonstrated high, statistically significant concordance on factual union characteristics: 98.6% observed agreement on union structure (monogamous vs. polygynous; Cohen’s κ = 0.954, p < 0.001), 91.4% on union duration (κ = 0.910, p < 0.001), and 91.1% on the number of surviving living children (κ = 0.903, p < 0.001). These foundational metrics confirm valid dyadic pairing across all 350 couples and demonstrate that subsequent discrepancies observed in gender beliefs and contraceptive practices reflect genuine perceptual and reporting divergence rather than data-linking error.

Qualitative interviews corroborated this alignment. During dyadic timeline exercises, spouses demonstrated synchronous recall of conjugal milestones, validating that linked records capture partnered dyads in shared domestic units.

### Sociodemographic Profile of Wives, Husbands, and Matched Couples

The quantitative sample comprised 350 matched married couples (700 individual respondents) in rural Zinder, Niger (**Table 1, Panel A**). Wives were notably younger: 38.9% were aged 35–49 (n = 136), 31.7% were 25–34 (n = 111), and 18.0% were ≤24 years (n = 63). Conversely, 74.9% of husbands were aged ≥35 (32.9% aged ≥50, n = 115), with none under 25. Literacy was extremely low: 82.0% of wives (n = 288) and 83.1% of husbands (n = 291) lacked schooling. Only 14.0% of wives and 8.3% of husbands completed primary school, while secondary schooling was attained by 4.0% of wives and 8.6% of husbands. Monogamous unions predominated (81.1% of wives, 81.4% of husbands), with ∼19% in polygynous marriages.

**Table 1.** Sociodemographic characteristics of wives, husbands, and matched couples (n = 350 couples / 700 individual respondents)

| **Panel A: Individual Characteristics (n=700)** |  |  |  |  |
|  | **Wives** |  | **Husbands** |  |
|  | **N** | **%** | **N** | **%** |
|---|---|---|---|---|
| Age |  |  |  |  |
| <= 24 | 63 | 18.0 | 0 | 0.0 |
| 25-34 | 111 | 31.7 | 88 | 25.1 |
| 35-49 | 136 | 38.9 | 147 | 42.0 |
| 50 + | 40 | 11.4 | 115 | 32.9 |
| **Panel A: Individual Characteristics (n=700)** |  |  |  |  |
|  | **Wives** |  | **Husbands** |  |
|  | **N** | **%** | **N** | **%** |
| Number of years living together |  |  |  |  |
| No response | 1 | 0.3 | 0 | 0.0 |
| <= 10 | 114 | 32.6 | 111 | 31.7 |
| 11-20 | 112 | 32.0 | 112 | 32.0 |
| 21 + | 123 | 35.1 | 127 | 36.3 |
| Education |  | 0.0 |  |  |
| None | 288 | 82.0 | 291 | 83.1 |
| Primary | 48 | 14.0 | 29 | 8.3 |
| Secondary + | 14 | 4.0 | 30 | 8.6 |
| Type of union |  |  |  |  |
| Monogamous | 284 | 81.1 | 285 | 81.4 |
| Polygamous | 66 | 18.9 | 65 | 18.6 |
| Total | 350 | 100.0 | 350 | 100.0 |
| **Panel B: Couple-Level Dyadic Characteristics (N = 350)** |  |  |  |  |
| Age difference |  |  |  |  |
| Husband older by ≤ 5 years | 113 | 32.3 |  |  |
| Husband older by 6–10 years | 119 | 34.0 |  |  |
| Husband older by ≥ 11 years | 118 | 33.7 |  |  |
| Number of years living together |  |  |  |  |
| <= 10 | 110 | 31.4 |  |  |
| 11-20 | 116 | 33.1 |  |  |
| 21 + | 124 | 35.5 |  |  |
| Education difference |  |  |  |  |
| Both uneducated | 244 | 69.7 |  |  |
| At least one educated | 106 | 30.3 |  |  |
| Total | 350 | 100.0 |  |  |

At the couple level (**Table 1, Panel B**), husbands were older by 6–10 years in 34.0% of couples (n = 119) and by ≥11 years in 33.7% (n = 118); only 32.3% had an age gap ≤5 years. Co-residence duration was evenly distributed: ≤10 years (31.4%), 11–20 years (33.1%), and ≥21 years (35.5%). In 69.7% of couples (n = 244), neither partner had schooling. The qualitative subsample comprised 29 marital units: 22 monogamous couples and 7 polygynous husbands with 14 co-wives (36 women, 29 men; **S2 Table**), displaying comparable educational profiles (77.8% of women and 58.6% of men without schooling).

### Spousal Reporting on Domestic Labor Division

Spouses exhibited substantial reporting divergence regarding daily domestic labor logistics (**Table 2**). Overall agreement was 36.0% for water collection (Cohen’s κ = 0.153, p < 0.001; AC1 = 0.149) and 32.6% for firewood collection (κ = 0.095, p = 0.003; AC1 = 0.111), reflecting slight agreement. Reporting asymmetry was highly directional. For water collection, 32.3% of wives reported sole responsibility compared to 15.7% recognized by husbands. Conversely, 32.3% of husbands claimed primary responsibility, whereas only 21.7% of wives credited them with this role. Mutual agreement on equal sharing occurred in only 3.7% of couples (n = 13), while 12.6% concordantly reported neither performed the task (relying on children or carts). For firewood collection, 35.7% of wives claimed sole responsibility versus 18.3% recognized by husbands, whereas 45.4% of husbands claimed primary responsibility compared to 28.3% of wives. Equal sharing was concordant in just 3.7% of couples.

**Table 2.** Dyadic Concordance: Gender Roles.

|  | **Husband (n=350)** |  |  |  |  |
|  | Wife alone /us-ually | Shared equally/done together | Husband alone/us-ually | No one, not appli-cable | Total |
|---|---|---|---|---|---|
| **1. Who usually does water collection?** |  |  |  |  |  |
| **Wife (n=350)** |  |  |  |  |  |
| Wife alone/usually | **9.4%** | 7.7% | 8.0% | 7.1% | 32.3% |
| Shared equally/done together | 2.9% | **3.7%** | 6.6% | 2.9% | 16.0% |
| Husband alone/usually | 0.9% | 4.3% | **10.3%** | 6.3% | 21.7% |
| No one, not applicable | 2.6% | 7.4% | 7.4% | **12.6%** | 30.0% |
| Total | 15.7% | 23.1% | 32.3% | 28.9% | 100.0% |
| **2. Who usually does wood collection?** |  |  |  |  |  |
| **Wife (n=350)** |  |  |  |  |  |
| Wife alone/usually | **10.3%** | 9.1% | 11.7% | 4.6% | 35.7% |
| Shared equally/done together | 3.7% | **3.7%** | 4.9% | 2.0% | 14.3% |
| Husband alone/usually | 2.9% | 5.1% | **16.6%** | 3.7% | 28.3% |
|  | **Husband (n=350)** |  |  |  |  |
|  | Wife alone /us-ually | Shared equally/done together | Husband alone/us-ually | No one, not appli-cable | Total |
| No one, not applicable | 1.4% | 6.0% | 12.3% | **2.0%** | 21.7% |
| Total | 18.3% | 24.0% | 45.4% | 12.3% | 100.0% |

Qualitative interviews revealed that this discordance was rooted in cross-gender conceptual non-equivalence rather than intentional misreporting. Husbands defined domestic ’help’ as financial provision, asset ownership (providing carts or donkeys), or granting permission. Wives, conversely, defined labor strictly as daily physical execution—drawing water from deep wells and carrying heavy loads. A couple in Dimiskir illustrated this semantic divide:

> *“I provide the cart or money to fetch water, so I share the work.”* **— Husband, Monogamous unit, Dimiskir**
>
> *“Paying for transport is helpful, but the daily burden of drawing and carrying water still falls entirely on me*.” **— Wife, Monogamous unit, Dimiskir**

Because men equate financial or logistical facilitation with ’sharing’ while women focus on physical burden, single-spouse surveys inevitably mischaracterize domestic labor allocation.

### Dyadic Concordance on Personal Gender Beliefs and Household Authority

Personal gender beliefs showed low to moderate concordance across four normative items (**Table 3**). On whether men should participate in domestic chores, agreement was 51.1% (κ = 0.098, p = 0.003; AC1 = 0.341). In 30.6% of couples (n = 107), the wife endorsed the traditional view that men should not participate while her husband reported an equitable view; reverse discordance occurred in 9.7% of couples. On whether men should listen to wives’ opinions on family matters, agreement was 62.6% (κ = 0.098, p = 0.005; AC1 = 0.534), driven primarily by 56.6% mutual rejection of consultation (n = 198).

**Table 3.** Dyadic Concordance: Gender beliefs.

|  | **Husband (n=350)** |  |  |  |
|  | Mostly yes/Always | Occasionally | No/Mostly no | Total |
|---|---|---|---|---|
| **1. Men should not participate in household work such as cooking, cleaning, or care for children** |  |  |  |  |
| **Wife (n=350)** |  |  |  |  |
| Mostly yes/Always | **14.0%** | 3.4% | 30.6% | 48.0% |
| Occasionally | 0.9% | **0.3%** | 2.3% | 3.4% |
| No/Mostly no | 9.7% | 2.0% | **36.9%** | 48.6% |
| Total | 24.6% | 5.7% | 69.7% | 100.0% |
| **2. Men should listen to their wives’ opinions regarding family matters** |  |  |  |  |
| **Wife (n=350)** |  |  |  |  |
| Mostly yes/Always | **6.0%** | 1.4% | 6.0% | 13.4% |
| Occasionally | 0.0% | **0.0%** | 0.9% | 0.9% |
| No/Mostly no | 24.6% | 4.6% | **56.6%** | 85.7% |
| Total | 30.6% | 6.0% | 63.4% | 100.0% |
| **3. A man has the right to insist that his wife should get pregnant, even if she does not want to** |  |  |  |  |
| **Wife (n=350)** |  |  |  |  |
| Mostly yes/Always | **16.6%** | 4.6% | 31.1% | 52.3% |
| Occasionally | 1.4% | **0.9%** | 1.1% | 3.4% |
| No/Mostly no | 23.4% | 8.9% | **12.0%** | 44.3% |
| Total | 41.4% | 14.3% | 44.3% | 100.0% |
| **4. A man has the right to stop his wife from using family planning if he does not want her to** |  |  |  |  |
| **Wife (n=350)** |  |  |  |  |
| Mostly yes/Always | **61.7%** | 3.1% | 10.6% | 75.4% |
| Occasionally | 2.9% | **0.0%** | 0.3% | 3.1% |
| No/Mostly no | 15.1% | 1.4% | **4.9%** | 21.4% |
| Total | 79.7% | 4.6% | 15.7% | 100.0% |

Agreement on whether a man has the right to insist on pregnancy was lowest at 29.4% (κ = -0.212, p < 0.001; AC1 = 0.008), with the negative Kappa indicating agreement below chance. In 31.1% of couples (n = 109), the wife endorsed this male right while her husband disagreed; in 23.4% (n = 82), the husband asserted it while the wife rejected it. Conversely, agreement regarding male contraceptive veto power was 66.6% (κ = 0.081, p = 0.026; AC1 = 0.592), driven by mutual endorsement of traditional authority: in 61.7% of couples (n = 216), both partners agreed that a man has the right to stop his wife from using family planning. Equitable concordance occurred in only 4.9% of couples (n = 17).

Qualitative narratives contextualized these patterns, exposing male survey identity performance alongside pervasive fear of community sanctions. In interviews, men often voiced progressive attitudes regarding spousal consultation to project modern norms before educated enumerators. However, wives clarified that household authority remains strictly patriarchal:

> *“He may listen when we talk quietly, but when a decision is made, a woman must comply.”* **— Wife, Monogamous unit, Mainari Chika**

Men explained that visibly deferring to wives or doing domestic chores carries acute social stigma. Community members mock men who yield domestic authority as ’mijin hadjiya’ (a man dominated by his wife):

> *“They’ll say it’s all over for the husband, he’s become mijin hadjiya.”* **— Female Community Member, FGD, Zinder**

Fear of this stigma compels husbands to uphold patriarchal veto power at home, even when holding favorable personal attitudes.

### Reproductive Health Agency, Spousal Approval, and Covert Contraceptive Practice

Marked reporting asymmetries emerged across contraceptive measures (**Table 4**). Couple agreement was 69.4% for ever use of family planning (κ = 0.395, p < 0.001; AC1 = 0.391) and 71.4% for current modern contraceptive use (κ = 0.336, p < 0.001; AC1 = 0.511). However, current modern use was reported by 38.0% of husbands (n = 133) compared to only 20.9% of wives (n = 73). In 22.9% of couples (n = 80), the husband reported current use while the wife reported non-use (husband-positive discordance).

**Table 4.** Dyadic Concordance: Contraceptive use.

|  | **Husband (n=350)** |  |  |
|  | No | Yes | Total |
|---|---|---|---|
| **1. Ever use of contraception** |  |  |  |
| **Wife (n=350)** |  |  |  |
| No | **37.7%** | 21.1% | 58.9% |
| Yes | 9.4% | **31.7%** | 41.1% |
| Total | 47.1% | 52.9% | 100.0% |
| **2. Current use of contraception** |  |  |  |
| **Wife (n=350)** |  |  |  |
| No | **56.3%** | 22.9% | 79.1% |
| Yes | 5.7% | **15.1%** | 20.9% |
| Total | 62.0% | 38.0% | 100.0% |
| **3. Husband approval for use** |  |  |  |
| **Wife (n=350)** |  |  |  |
| No | **26.0%** | 28.6% | 54.6% |
| Yes | 11.1% | **34.3%** | 45.4% |
| Total | 37.1% | 62.9% | 100.0% |

Qualitative interviews revealed this husband-positive gap was driven by male survey identity performance; husbands framed birth spacing as an elite attribute, professing adoption to project modern sophistication:

> *“Birth spacing is for intellectuals, those who are educated and civilized.”* **— Husband, Monogamous unit, Guidan Gazobi**

On perceived spousal approval, agreement was 60.3% (κ = 0.224, p < 0.001; AC1 = 0.211). In 28.6% of couples (n = 100), the husband approved, but his wife perceived disapproval. Under extended-family surveillance, men avoid endorsing contraception at home to prevent community gossip, leaving wives to assume opposition.

Conversely, wife-positive discordance (wife reports current modern use, husband reports non-use) occurred in 5.7% of all couples (n = 20; Table 4). Because 73 wives reported current modern use, this indicates that 27.4% of active female modern method users (20/73) practiced covertly without spousal knowledge. Furthermore, on an individual follow-up inquiry evaluating spousal awareness, 9.6% of female users (7/73) explicitly confirmed that their husbands were completely unaware of their practice. Women deployed boundary rules to adopt discreet injectables (DMPA) at health centers when negotiation was blocked by male veto power. In Kilaloum, this secret practice was directly voiced:

> *“Until now we have not decided to adopt a contraceptive method.”* **— Husband,** Polygamous unit, Kilaloum
>
> *“I go to the CSI [integrated health center] for the injection every 3 months; now it’s been 3 years that I haven’t had another pregnancy.”* **— Wife, Polygamous unit, Kilaloum**

Another wife similarly affirmed the protective rationale behind covert practice:

> *“When he refuses, I will dare to adopt a method myself because I cannot let my children suffer. I keep quiet about this out of fear of judgment.”* **— Wife, Monogamous unit, Mainari Chika**

Covert contraception thus represents an adaptive exercise of female reproductive agency under unequal gender power.

### Exploratory Differentials in Dyadic Concordance

Exploratory subgroup analyses examined concordance variations across spousal age gaps, education, union duration, union structure, and baseline study arms (**Table 5**). Concordance displayed modest, non-linear variations without consistent linear trends. For water collection, agreement was 38.9% among couples with age differences ≤5 years (κ = 0.204), 35.3% for gaps of 6–10 years (κ = 0.143), and 33.9% for gaps ≥11 years (κ = 0.097). Couples with an educated partner showed higher agreement on spousal contraceptive approval (64.2%, κ = 0.258 vs. 58.6%, κ = 0.206), but slightly lower agreement on current use (67.9%, κ = 0.342 vs. 73.0%, κ = 0.318). Across union structures, agreement on current modern contraceptive use was comparable between monogamous couples (71.2%, κ = 0.332, AC1 = 0.510) and two-wife polygynous unions (70.7%, κ = 0.310, AC1 = 0.493), but was substantially higher among three-wife unions (85.7%, κ = 0.696, AC1 = 0.736), though the latter subgroup was small (n = 7). Across study arms, baseline agreement was 70.0% in program villages with Husbands’ Schools (Arms 1–2 combined; κ = 0.307, AC1 = 0.487) and 75.0% in comparison villages without Husbands’ Schools (Arm 3; κ = 0.411, AC1 = 0.572), establishing observational parity across community exposure settings prior to intervention rollout.

**Table 5.** Differentials in dyadic concordance (n=350 couples)

| **Variables** | **Concordance statistics** | **Overall** | **Age difference** |  |  | **Education Difference** |  | **Years living together** |  |  | **Number of wives** |  |  | **Arm** |  |
|  |  |  | <= 5 | 6-10 | 11 + | Both uneducated | At least one educated | <= 10 | 11-20 | 21 + | 1 | 2 | 3 | Arms 1-2 | Arm 3 |
|---|---|---|---|---|---|---|---|---|---|---|---|---|---|---|---|
| Gender roles: Water collection | % agreement | 36.0 | 38.9 | 35.3 | 33.9 | 39.3 | 28.3 | 35.5 | 41.4 | 31.5 | 35.1 | 39.7 | 42.9 | 38.4 | 30.0 |
|  | Cohen's Kappa | 0.153 | 0.204 | 0.143 | 0.097 | 0.192 | 0.057 | 0.126 | 0.227 | 0.007 | 0.140 | 0.203 | 0.282 | 0.183 | 0.079 |
|  | Gwet_AC | 0.149 | 0.188 | 0.140 | 0.128 | 0.195 | 0.045 | 0.147 | 0.221 | 0.114 | 0.137 | 0.204 | 0.247 | 0.181 | 0.069 |
| Gender roles: Wood collection | % agreement | 32.6 | 30.1 | 34.5 | 33.1 | 34.0 | 29.2 | 37.3 | 35.3 | 25.8 | 31.9 | 34.5 | 42.9 | 34.0 | 29.0 |
|  | Cohen's Kappa | 0.095 | 0.079 | 0.110 | 0.102 | 0.107 | 0.058 | 0.136 | 0.094 | 0.010 | 0.094 | 0.078 | 0.176 | 0.090 | 0.058 |
|  | Gwet_AC | 0.111 | 0.078 | 0.139 | 0.116 | 0.133 | 0.064 | 0.185 | 0.157 | 0.019 | 0.101 | 0.144 | 0.266 | 0.135 | 0.071 |
| Gender beliefs: Men should not participate in household work | % agreement | 51.1 | 46.9 | 48.7 | 57.6 | 50.4 | 52.8 | 47.3 | 50.9 | 54.8 | 53.7 | 41.4 | 28.6 | 50.4 | 53.0 |
|  | Cohen's Kappa | 0.098 | -0.001 | 0.066 | 0.225 | 0.109 | 0.081 | 0.110 | 0.060 | 0.143 | 0.141 | -0.051 | -0.207 | 0.071 | 0.170 |
|  | Gwet_AC | 0.341 | 0.286 | 0.312 | 0.425 | 0.329 | 0.369 | 0.285 | 0.339 | 0.394 | 0.374 | 0.223 | -0.429 | 0.338 | 0.351 |
| Gender beliefs: Man should listen to wife's opinions | % agreement | 62.6 | 59.3 | 67.2 | 61.0 | 63.1 | 61.3 | 54.5 | 68.1 | 64.5 | 60.7 | 69.0 | 85.7 | 64.4 | 58.0 |
|  | Cohen's Kappa | 0.098 | 0.066 | 0.160 | 0.077 | 0.092 | 0.110 | 0.044 | 0.142 | 0.102 | 0.092 | 0.129 | 0.000 | 0.095 | 0.099 |
|  | Gwet_AC | 0.534 | 0.486 | 0.596 | 0.516 | 0.543 | 0.513 | 0.415 | 0.611 | 0.564 | 0.507 | 0.624 | 0.835 | 0.562 | 0.462 |
| Gender beliefs: Man has the right to insist that his wife should get pregnant | % agreement | 29.4 | 38.9 | 26.1 | 23.7 | 27.5 | 34.0 | 29.1 | 27.6 | 31.5 | 31.2 | 22.4 | 14.3 | 28.8 | 31.0 |
|  | Cohen's Kappa | -0.212 | -0.059 | -0.252 | -0.331 | -0.249 | -0.126 | -0.155 | -0.309 | -0.169 | -0.195 | -0.238 | -0.400 | -0.216 | -0.170 |
|  | Gwet_AC | 0.008 | 0.145 | -0.038 | -0.068 | -0.018 | 0.070 | -0.009 | 0.000 | 0.034 | 0.038 | -0.106 | -0.235 | 0.001 | 0.028 |
| Gender beliefs: Man can stop wife using family planning | % agreement | 66.6 | 68.1 | 67.2 | 64.4 | 68.4 | 62.3 | 65.5 | 62.9 | 71.0 | 64.9 | 75.9 | 57.1 | 67.6 | 64.0 |
|  | Cohen's Kappa | 0.081 | 0.081 | 0.147 | 0.041 | 0.109 | 0.025 | 0.113 | 0.039 | 0.108 | 0.061 | 0.236 | -0.105 | 0.090 | 0.063 |
|  | Gwet_AC | 0.592 | 0.615 | 0.595 | 0.567 | 0.617 | 0.533 | 0.571 | 0.544 | 0.653 | 0.569 | 0.713 | 0.478 | 0.606 | 0.556 |
| Contraceptive use: Ever use of contraception | % agreement | 69.4 | 72.6 | 70.6 | 65.3 | 67.6 | 73.6 | 74.5 | 62.9 | 71.0 | 70.9 | 62.1 | 71.4 | 68.8 | 71.0 |
|  | Cohen's Kappa | 0.395 | 0.450 | 0.428 | 0.315 | 0.349 | 0.463 | 0.488 | 0.256 | 0.419 | 0.423 | 0.256 | 0.417 | 0.383 | 0.424 |
|  | Gwet_AC | 0.391 | 0.453 | 0.413 | 0.309 | 0.367 | 0.483 | 0.495 | 0.268 | 0.440 | 0.419 | 0.249 | 0.440 | 0.379 | 0.421 |
| Contraceptive use: Current use of contraception | % agreement | 71.4 | 68.1 | 73.9 | 72.0 | 73.0 | 67.9 | 77.3 | 60.3 | 76.6 | 71.2 | 70.7 | 85.7 | 70.0 | 75.0 |
|  | Cohen's Kappa | 0.336 | 0.240 | 0.427 | 0.333 | 0.318 | 0.342 | 0.481 | 0.207 | 0.289 | 0.332 | 0.310 | 0.696 | 0.307 | 0.411 |
|  | Gwet_AC | 0.511 | 0.457 | 0.547 | 0.529 | 0.562 | 0.395 | 0.601 | 0.251 | 0.658 | 0.510 | 0.493 | 0.736 | 0.487 | 0.572 |
| Contraceptive use: Husband approval for use | % agreement | 60.3 | 60.2 | 57.1 | 63.6 | 58.6 | 64.2 | 68.2 | 62.1 | 51.6 | 61.1 | 56.9 | 57.1 | 60.0 | 61.0 |
|  | Cohen's Kappa | 0.224 | 0.215 | 0.179 | 0.282 | 0.206 | 0.258 | 0.365 | 0.221 | 0.076 | 0.232 | 0.190 | 0.276 | 0.239 | 0.219 |
|  | Gwet_AC | 0.211 | 0.210 | 0.149 | 0.275 | 0.173 | 0.313 | 0.365 | 0.295 | 0.036 | 0.227 | 0.140 | 0.143 | 0.209 | 0.221 |

Qualitative interviews explain why demographic markers did not produce sharp differentials: pervasive patriarchal norms govern household dynamics across all strata. The persistence of discordance across age, education, and village contexts confirms that spousal communication barriers are structural and community-wide, underscoring the need for universal gender-transformative couples’ curricula.

## Discussion

### Structural Health Equity and the “Separate Realities” of the Marital Dyad

This mixed-methods investigation provides compelling empirical evidence that married couples in rural Zinder, Niger navigate everyday domestic governance, gender authority, and reproductive health across fundamentally divergent perceptual planes. Whereas spouses exhibited near-perfect alignment on objective household parameters, concordant reporting disintegrated across subjective operational domains. Interspousal agreement was strikingly low for domestic labor responsibilities (32.6% for firewood and 36.0% for water collection), low-to-moderate for personal gender beliefs (29.4% to 66.6%), and marked by pronounced directional asymmetries regarding modern contraceptive use and perceived spousal approval.

These pervasive disconnects challenge conventional unitary economic models that assume shared utility, as well as cooperative bargaining frameworks that presuppose pooled information and open domestic dialogue [11,14,17]. In rural Sahelian contexts characterized by high fertility rates (∼6.7 births per woman), early marriage, and female literacy below 15%, the “separate realities” documented here cannot be reduced to simple interpersonal communication friction or individual knowledge deficits. Rather, drawing on Connell’s Theory of Gender and Power [24], these divergent realities represent structural determinants of health inequity embedded in institutionalized patriarchal headship, rigid gendered divisions of labor, and women’s severe economic vulnerability [2,25]. When public health interventions fail to account for these structural divides, relying instead on single-spouse proxy surveys, they obscure intra-household information bottlenecks and systematically misestimate community readiness for reproductive health transformation [4,18,21].

### Conceptual Non-Equivalence Across Genders as a Measurement Contribution

A central methodological contribution of this study is the demonstration that dyadic discordance in survey responses is largely driven by gender-divergent conceptual frameworks rather than random reporting error or bad faith. In evaluating domestic labor division (Table 2), husbands reported holding primary responsibility for water and firewood collection at rates two to three times higher than their wives acknowledged. Qualitative dyadic probing resolved this apparent contradiction by uncovering profound differences in semantic operationalization: husbands conceptualize domestic “assistance” through financial facilitation, granting verbal permission, or providing logistical assets (such as donkeys or transport carts), whereas wives evaluate labor strictly through the prism of unassisted physical execution (drawing heavy buckets from deep wells and hauling loads over long distances).

A parallel conceptual divergence emerged regarding spousal communication and family planning consultation. While men frequently reported discussing reproductive matters or listening to wives’ opinions in abstract terms (Table 3), paired qualitative narratives revealed that men frequently equate “discussion” with one-directional announcement or instructional directive. Conversely, wives conceptualize communication as mutual negotiation, noting that passive listening during private bedtime conversations does not alter absolute male veto authority when formal domestic decisions are sealed. This semantic gap illuminates a critical vulnerability in standard population-based surveys, such as the DHS, which routinely administer identical survey prompts to men and women without verifying semantic equivalence [13,20,21]. Our findings indicate that unless survey instruments are ethnographically calibrated to capture gender-specific meanings of labor and dialogue, single-gender or uncontextualized dyadic metrics risk producing misleading assessments of domestic equity and male engagement.

### Nuanced Relational Agency, Social Desirability, and the Mijin Hadjiya Paradox

Our findings dismantle monolithic depictions of rural Sahelian gender relations by revealing a dynamic interplay between male normative vulnerability and women’s tactical agency. Rather than functioning as unyielding patriarchal gatekeepers, husbands exhibited substantial internal heterogeneity. In qualitative interviews, men candidly acknowledged the crushing economic burden of supporting large families amidst recurring Sahelian climate shocks, expressing private appreciation for birth spacing. Yet, this internal receptivity was constrained by powerful injunctive community social norms that strictly punish visible deviations from traditional masculinity [3,5,27].

Foremost among these social pressures is the intense community stigma attached to becoming a mijin hadjiya—a Hausa epithet denoting a man submissive to his wife [27]. Because rural compounds are physically permeable and subject to constant surveillance by co-wives, in-laws, and neighbors, men live in acute fear of public ridicule should they appear to yield domestic authority to female preferences [5,27]. This fear generates a behavioral paradox: in encounters with educated survey enumerators, husbands engage in survey identity performance, projecting progressive, egalitarian attitudes (“birth spacing is for intellectuals”) to align with perceived modern norms; yet, within the household, they withhold open spousal approval to protect their patriarchal standing. Consequently, favorable individual male attitudes fail to translate into conjugal dialogue, generating the 28.6% informational bottleneck documented in Table 4, where husbands personally approved of contraception while their wives perceived them as opposed [5,10,17].

### Covert Contraceptive Practice as Adaptive Agency and Boundary Management

In the presence of entrenched male veto power (supported by 61.7% joint spousal endorsement in Table 3) and pervasive informational bottlenecks, rural Nigerien women do not remain passive bystanders. Instead, they exercise decisive tactical agency through strategic privacy and boundary management. In our sample, wife-positive discordance—where wives reported modern contraceptive use while husbands reported non-use—occurred in 5.7% of all couples (n = 20), accounting for 27.4% of all active female modern method users (20 of 73 users). Furthermore, on direct inquiry, 9.6% of female users (7/73) explicitly confirmed that their spouses were completely unaware of their practice.

Qualitative couple narratives illuminate how women construct rigid privacy boundaries to manage relational risk and safeguard their physical survival. When overt requests for birth spacing are rejected by husbands or blocked by pronatalist in-laws, women deliberately select user-independent, discreet technologies—specifically three-month injectable progestins (DMPA)—that leave no domestic packaging, physical footprint, or daily routine visible within shared domestic quarters. As articulated in paired narratives from Kilaloum and Mainari Chika, covert contraception represents a rational, life-affirming exercise of bodily autonomy aimed at preserving maternal health and protecting existing children from starvation under severe resource scarcity [7,8]. Rather than being framed pathologically as marital deception, covert uptake must be understood as an essential adaptive survival mechanism that women deploy within asymmetric structural power regimes [4,13,15].

### Implications for Measurement and Service Delivery

Taken together, these baseline findings carry key implications for reproductive health research and service delivery in the Sahel. First, routine monitoring and evaluation frameworks that rely solely on single-spouse proxy reporting risk misreading performative male responses as household consensus while obscuring the 28.6% interspousal approval bottleneck documented here; incorporating brief, ethnographically calibrated dyadic indicators can help programs track genuine relational shifts. In parallel, while engaging men and community gatekeepers remains essential to shift injunctive norms such as *mijin hadjiya* stigma, reproductive health programs must concurrently protect women’s confidential, voluntary access to discreet contraceptive methods so that male-engagement efforts do not inadvertently reinforce gatekeeping when spousal negotiation is blocked.

### Strengths and Limitations

This study possesses several notable methodological strengths, including a matched population-based dyadic design linking 350 couples across 45 villages, simultaneous independent spousal interviews conducted by sex-matched Hausa enumerators to prevent collusion, and the integration of Gwet’s AC1 alongside Cohen’s Kappa to resolve the prevalence paradox inherent in skewed contraceptive baselines [33]. Furthermore, nesting 29 qualitative dyadic units within quantitative exposure arms enabled iterative triangulation between statistical metrics and lived household narratives, satisfying COREQ standards of mixed-methods transparency.

Nonetheless, two overarching methodological limitations warrant candid acknowledgment. First, dyadic survey research lacks an external criterion standard, meaning neither spouse’s account can be treated as objective benchmark truth; reporting discrepancies inherently reflect perceptual divergence, recall constraints, social desirability, and survey identity performance among husbands interacting with educated research staff, potentially compounded by couple-consent selection toward less conflictual dyads [11,21]. Second, while matching polygynous husbands to a single index wife preserved statistical independence without clustering inflation, this dyadic reductionism cannot fully capture compound-wide reproductive negotiations and power hierarchies among co-wives; future longitudinal studies should explicitly model multi-wife household clusters across the life course [18]

## Conclusion

Bridging the “separate realities” inhabited by husbands and wives in rural Niger requires moving beyond unitary household models and recognizing conjugal discordance as a structural determinant of reproductive health inequity. Our findings demonstrate that while spouses share high concordance on factual demographic milestones, their everyday domestic realities and reproductive negotiations are fractured by entrenched patriarchal authority, gendered semantic divides, and pervasive social stigma. Discrepancies in domestic labor reporting reflect conceptual non-equivalence rather than measurement error, while discordance in personal gender beliefs exposes how men’s abstract endorsements of gender equity are constrained in practice by the acute social fear of being stigmatized as a mijin hadjiya.

These findings carry vital lessons for reproductive health programming and measurement across the Sahel. Single-spouse surveys and male-exclusive initiatives risk misinterpreting performative survey declarations for authentic household consensus, obscuring the persistent informational bottlenecks that impede spousal communication. Moving forward, family planning and maternal health initiatives must evolve toward gender-synchronized, dyadic strategies that actively engage community and religious gatekeepers to redefine equitable conjugal partnership. Crucially, such efforts must work in tandem with the primary healthcare system to fiercely safeguard female confidentiality and voluntary access. When male veto authority restricts dialogue, women’s recourse to user-independent, covert contraception represents a necessary exercise of bodily autonomy to safeguard maternal and child wellbeing. Ultimately, advancing reproductive health equity in high-fertility patriarchal contexts demands honoring women’s privacy boundaries while steadily dismantling the structural norms that necessitate secrecy in the first place.

## Data Availability

Due to ethical and legal restrictions established by the Comité National d’éthique pour la Recherche en Santé (CNERS) in Niger and the Institutional Review Board of the University of California San Diego, full raw datasets and qualitative transcripts cannot be made publicly available without restriction to protect the privacy and confidentiality of study participants. The data contain sensitive personal and relational disclosures regarding marital dynamics, gender norms, and covert modern contraceptive use within small rural village communities. De-identified minimal quantitative data will be made available to qualified researchers for secondary research purposes upon approval of a formal data sharing agreement. Data access requests may be directed to the Data Access Committee at EVIHDAF (contact via).

## Acknowledgements

The authors extend their sincere gratitude to the traditional community chiefs, religious leaders, and village authorities across the 45 participating communities in Damagaram Takaya department, Zinder region, Niger, for facilitating community entry and supporting this research. We are indebted to the 350 couples who generously shared their time and personal experiences. We also thank the dedicated field research staff, particularly the native Hausa-speaking enumerators and supervisors from the Zinder region, for their tireless commitment to data quality and participant safeguarding throughout data collection.

We gratefully acknowledge our institutional partners for their instrumental roles in study execution: the Agency for All project staff at the University of California San Diego’s Center on Gender Equity and Health (UCSD-GEH) for their critical role in designing and overseeing baseline data collection and analysis; Save the Children (US Headquarters and Niger Country Office); Equimundo for facilitating the intervention and research processes; and GRADE Africa for serving as the Niger data collection partner and providing vital support in data analysis. Finally, we extend our sincere thanks to Dr. Hadiza Kadri (then Niger Country Director, EVIHDAF) and Hidayatou Mohamadou (then Research Officer at HQ, EVIHDAF) for their invaluable contributions to data collection and analytical coordination.

## Supporting Information

**S1 Checklist**. Inclusivity in global research questionnaire.

Questionnaire detailing ethical, cultural, and scientific considerations, including local investigator leadership, community partnership, and capacity sharing in rural Zinder, Niger.

**S1 Table**. Operational definitions and survey prompts across nine evaluated variables.

Item identifiers, analytical domains, verbatim survey prompts (Hausa and English), and response categorization for domestic labor division, personal gender beliefs, and modern contraceptive use.

**S2 Table**. Sociodemographic profile of the qualitative dyadic subsample.

Marital structure, age distribution, parity, and educational attainment across 29 purposively selected marital units (22 monogamous and 7 polygamous with 14 co-wives).

